# Infection risk and plasma proteome trajectories in very preterm infants born small for gestational age

**DOI:** 10.64898/2026.12.02.26369470

**Authors:** Ole Bæk, Pingping Jiang, Allan Stensballe, Lise Aunsholt, Gitte Zachariassen, Per Torp Sangild, Duc Ninh Nguyen

## Abstract

**Background:** Very preterm infants born small-for-gestational-age (SGA) are more often treated for suspected infection after birth. We examined whether SGA status was associated with infection risk and with plasma protein and inflammatory cytokine profiles during the first postnatal month.

**Methods:** We analyzed plasma samples from 229 very preterm infants in the FortiColos fortification trial (NCT03537365). Suspected infection was defined as at least five consecutive days of intravenous antibiotic treatment. Up to three samples were collected from all infants at different timepoints on postnatal days 5 to 26. Actual postnatal age was modelled as a continuous variable in analyses of protein and cytokine trajectories. We compared infection occurrence and plasma profiles between SGA and appropriate-for-gestational-age (AGA) infants and performed pathway enrichment analyses.

**Results:** Suspected infection occurred in 43% of SGA and 28% of AGA infants. The adjusted hazard ratios were 1.85 (95% CI 1.12–3.07, *P* = 0.017) for one infection and 1.84 (95% CI 1.17– 2.88, *P* = 0.008) for recurrent infections. Across the sampling period, SGA status was associated with differences in the abundance of 17 of 247 proteins, including higher S100A9, IL-6, CCL2 and CCL13 and lower complement factor D. Protein and cytokine trajectories over time were similar between groups. Pathway enrichment highlighted glycolysis and Toll-like receptor signaling among proteins elevated in SGA infants and complement and humoral immune pathways among those reduced. When censoring samples collected after onset of suspected infection, 10 of the 17 protein differences remained significant, with similar estimates.

**Conclusions:** SGA infants had a higher risk of suspected infection and a distinct circulating protein profile, marked by differences in proteins involved in inflammation and glucose metabolism. The persistence of several protein differences in pre-infection samples argues against infection explaining these differences and suggests that they may precede and contribute to infection susceptibility.

## Introduction

Very preterm infants born small for gestational age (SGA) have increased susceptibility to neonatal complications, including both early- and late-onset infections^1–3^. SGA preterm infants also show reduced circulating leukocyte counts and lower cytokine production following *ex vivo* whole blood stimulation ^4–7^. SGA is defined by birth weight relative to gestational age and does not necessarily indicate pathological growth restriction ^8^ Some SGA infants may therefore represent the lower end of normal birth weight variation, whereas others may have experienced intrauterine growth restriction (IUGR), referring to impaired foetal growth due to an underlying pathological process ^8,9^. Conversely, infants affected by IUGR may have a birth weight within the appropriate-for-gestational-age (AGA) range. These distinctions complicate comparisons of immune development across studies. Differences in immune development among SGA infants could reflect the underlying pathology responsible for restricted foetal growth or be a consequence of the limited reserves of smaller newborns. However, the extent to which immune development differs between SGA and AGA infants remains unclear.

A defining feature of SGA infants is their small body size, often accompanied by reduced fat, muscle, and glycogen stores^10–12^. Previous studies have also identified differences in cord blood proteins involved in lipid transport and metabolism between both IUGR and SGA infants and their AGA peers^13–15^. These limited metabolic reserves may affect their ability to respond to infections, which impose substantial energy demands on the host^16^. Activation of immune cells requires metabolic reprogramming, including increased glycolysis to support inflammatory responses and pathogen clearance^17,18^. At the same time, energy must be allocated to maintain organ function, tissue repair, and growth^19,20^. Reduced availability of metabolic substrates may therefore limit the ability of SGA infants to meet these competing demands. Thus, increased infection susceptibility in SGA infants may partly reflect metabolic limitations rather than differences in immune function alone.

The circulating proteome changes substantially after preterm and term birth, capturing proteins involved in both immunity and metabolism, reflecting the broad physiological processes that occur postnatally^21,22^. Importantly immune profiles differ between preterm and term infants at birth, they converge over the following weeks, and postnatal age is a major determinant of circulating protein profiles^23,24^. Repeated postnatal sampling has also demonstrated plasma proteomic differences between children born after IUGR and those not, indicating that these differences extend beyond birth^25^. More recently, a longitudinal study of 67 preterm infants, including 18 born SGA, showed differences in postnatal protein profiles, including proteins involved in immune responses^26^. However, evidence remains limited regarding whether these SGA-associated differences evolve over time or how they relate to postnatal infections. Likewise, elevated levels of inflammatory cytokines in cord blood of both SGA and IUGR infants are well described^27–30^. Nevertheless, as with the circulating proteins, it is less known whether these differences persist into the postnatal period or if the trajectories of cytokines differ between SGA and AGA infants.

Therefore, to investigate immune development in SGA infants we used the FortiColos clinical trial where very preterm infants were randomized to receive either a standard or a fortifier based on bovine colostrum (BC), based on its putative anti-inflammatory properties^31–36^. In a secondary analysis of the trial, we found that the BC-based fortifier affected SGA infants differently than those born AGA, increasing their risk of infection and with elevated levels of plasma anti-inflammatory cytokines^37^. This indicates that SGA infants are more susceptible to interventions that affect their developing immune systems and may suggest overall differences in immune development. With this background we used the same trial to examine SGA-associated infection risk as well as protein and cytokine trajectories during the first month of life and asked whether any differences were present before onset of suspected infections.

We aimed to compare suspected infection risk between very preterm SGA and AGA infants and to characterize differences in their plasma protein and cytokine profiles during the first postnatal month. We also examined whether these differences were present in samples collected before suspected infection, to assess whether they might precede, rather than reflect infections. Our study is, to our knowledge, the largest longitudinal proteomic study comparing SGA and AGA preterm infants. We found that SGA increases the risk of suspected infection, together with changes in several plasma proteins and cytokines across the first 3 weeks of life. Particularly, proteins associated with inflammation and energy metabolism showed different levels in SGA infants, however without any differences in the overall developmental profile of plasma proteins over time. The differences between groups remained after excluding the samples collected after onset of the suspected infections, suggesting these differences may contribute to the increased sensitivity to infection.

## Methods

### Study design and participants

This study was an observational cohort study, nested within a randomized controlled trial, using stored plasma samples from FortiColos (ClinicalTrials.gov NCT03537365), an open-label, multicentre randomized trial conducted at eight neonatal units in Denmark between November 2017 and October 2020. The main clinical endpoints and protocol of the trial have already been published^36,38^. In short, the trial enrolled infants born at 26+0 to 30+6 weeks of gestation who required human milk-fortification. Infants with major congenital anomalies, previous gastrointestinal surgery or formula feeding before enrolment were excluded. Infants received mother’s own milk and/or donor human milk and were allocated 1:1 to bovine colostrum (ColoDan, Biofiber-Damino, Denmark) or a conventional bovine milk-based fortifier (PreNAN FM85, Nestlé, Switzerland), stratified by SGA status. Fortification was initiated according to local clinical guidelines and the trial intervention continued until 34+6 weeks of postmenstrual age or discharge. The trial was approved by the Regional Scientific Ethical Committee of Southern Denmark (S-20130010 and S-20170095) and the Danish Data Protection Agency (17/33672). Written informed consent was obtained from parents or legal guardians before enrolment, and the study was conducted in accordance with the Declaration of Helsinki.

### Clinical data and classification of SGA

Perinatal characteristics, gestational age, sex, birthweight, fortification allocation and antibiotics use have already been published^36,37^. SGA was defined as a birthweight Z-score of -2 or lower using the sex-specific Swedish growth reference of Niklasson and Albertsson-Wikland^39^. Infants above this threshold were designated as AGA. Postnatal age was expressed as continuous day of life (DOL), with the date of birth designated DOL 0. Analysis populations were defined separately for clinical outcomes and each assay according to data availability (See Figure 1A).

**Figure 1.**
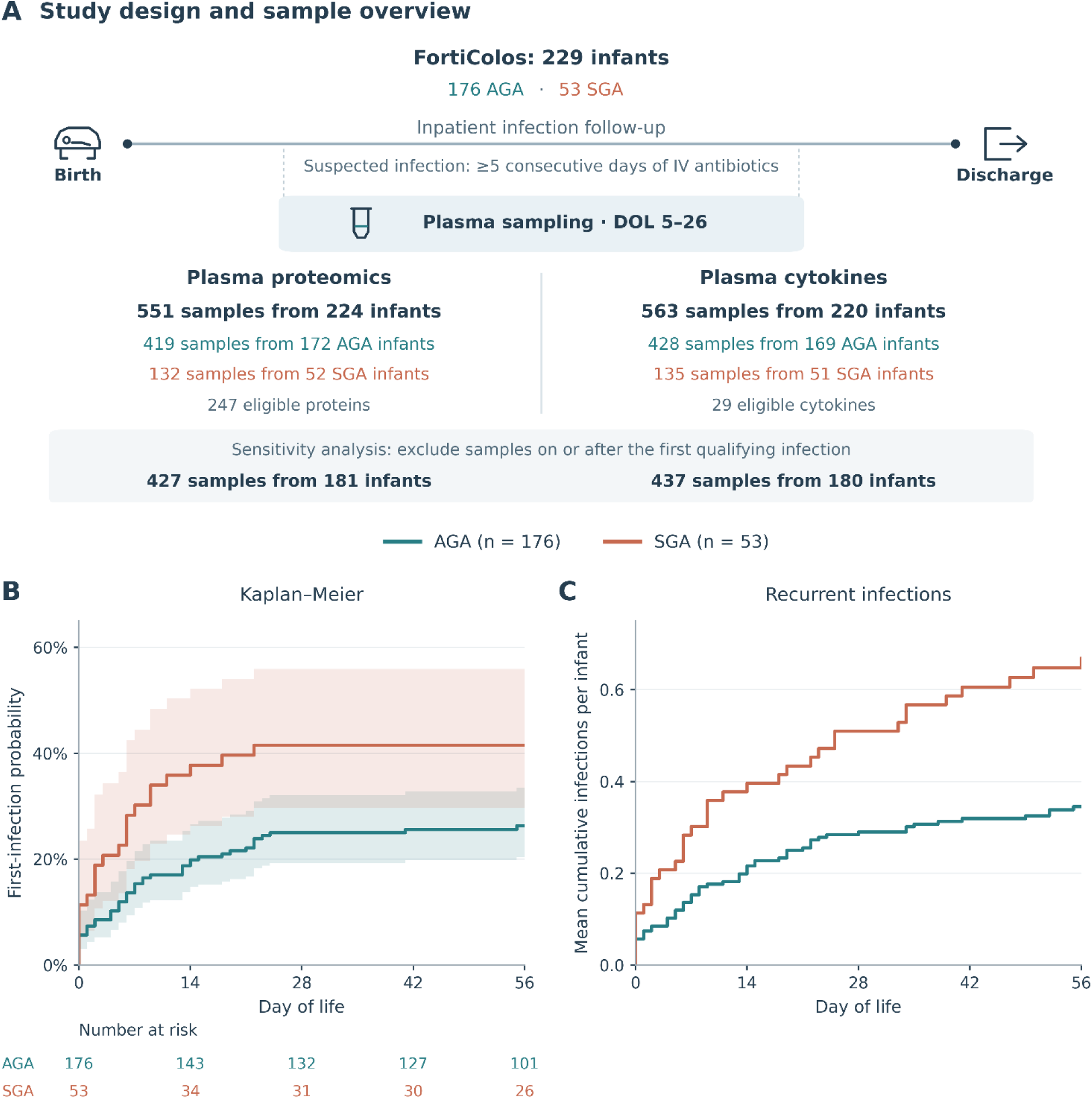
Study overview and suspected infections in SGA and AGA infants. **(A)** Clinical cohort and assay datasets, including sample availability for the primary and sensitivity analyses. (B) Kaplan–Meier first-infection probability, with 95% confidence intervals and numbers at risk. (C) Unadjusted mean cumulative infection counts, including recurrent episodes. Follow-up was censored at discharge. DOL, day of life; SGA, small for gestational age; AGA, appropriate for gestational age.

### Definition of suspected infection

A suspected infection was defined from intravenous antibiotic records as a treatment course lasting at least five consecutive days, consistent with the definition used in the trial protocol^36^. Onset was assigned to the first treatment day of a qualifying course. Courses separated by more than 24 hours without treatment were considered separate episodes. Blood culture positivity or an elevated C-reactive protein concentration was not consistently available across participating units^37^.

### Blood sampling

Blood samples were collected at three planned visits: before fortification began and approximately 1 and 2 weeks after its initiation. The actual postnatal age at sampling varied between infants (DOL 5–26). In all analyses actual postnatal age at each sample (DOL) was modelled as a continuous variable rather than by nominal visit. Sampling was generally performed before a meal. Up to 500 µL of blood was collected into EDTA tubes, cooled and centrifuged at 2500 × *g* for 10 minutes at 4 °C to separate plasma, which was stored at −80 °C until analysis.

### Plasma proteomics

Relative plasma protein abundance was measured by quantitative proteomics using mass spectrometry as described previously^40^. Plasma was diluted 1:10 in cold lysis buffer containing 1% sodium dodecyl sulphate, 100 mM ammonium bicarbonate, 10 mM tris(2-carboxyethyl)phosphine and 40 mM 2-chloroacetamide at pH 8.5. Samples were processed using automated universal solid-phase-enhanced sample preparation (uSP3), and proteins were digested at 37°C using a trypsin/Lys-C mixture at 1 µg per 100 µg protein. Peptides were dried by vacuum centrifugation and reconstituted in 2% acetonitrile in mass spectrometry-grade acidified water. Peptide concentrations were determined using the Pierce Quantitative Peptide Assay Kit (Thermo Scientific, Bremen, DE), and 400 ng was analysed by ultra-performance liquid chromatography (Dionex RSLC Proflow, Thermo Scientific, Holland) coupled to a timsTOF Pro mass spectrometer (Bruker, Bremen, Germany) using a 35min effective gradient with technical replicates and in-between QC standards. Proteins were identified and normalized using Spectronaut directDIA+ (Biognosys,Switzerland) with default settings against the human UniProt reference database at an identification false discovery rate of 1%. The mass spectrometry data and unfiltered search output are deposited and publically available in the ProteomeXchange Consortium via PRIDE under accession PXD053348^40^.

### Cytokines

Detailed description of the cytokine measurements has been published elsewhere^37^. In brief, 29 cytokines, chemokines and growth factors were measured using multiplex V-PLEX immunoassays (Meso Scale Diagnostics, Rockville, MD, USA) according to the manufacturer’s instructions.

Values below the assay detection limit but above the blank were assigned half the concentration of the lowest calibration standard for the relevant analyte.

### Preparation of biomarker data

The protein and cytokine analyses were restricted to samples collected at DOL 5-26. Eligibility for inclusion in the current study was assessed separately for each protein, cytokine and hormone. A protein/cytokine marker required positive values in at least 70% of samples in each of the SGA and AGA groups, observations from at least 10 infants in each group, and at least five usable observations per group in each of the DOL windows 5-10, 11-18 and 19-26. Marker values were log2-transformed and available observations were used separately for each marker, allowing infants with incomplete sampling to contribute measurements.

### Data processing and statistics

All analyses were performed using Stata (v 14.2, StataCorp, USA).

### Infection risk

To assess if SGA status increased the risk of suspected infections we included infants with available antibiotics records in a time-to-event analyses. Further incidence of suspected infection in SGA and AGA infants was compared with Fischer’s exact test. Cox proportional hazards models estimated the association between SGA status and time to first infection, adjusting for gestational age, randomization group and sex, with robust standard errors and Breslow handling of ties. The proportional hazards assumption was assessed using global and covariate-specific Schoenfeld residual tests. Recurrent infections were evaluated using a similar cox model, with the same adjustment and standard errors clustered by infant. In this analysis infants continued to contribute follow-up after an infection until discharge^41^ . In both models, associations were reported as hazard ratios with 95% confidence intervals and nominal P < 0.05 was considered significant.

### Protein and cytokine abundance trajectories

Longitudinal protein and cytokine levels were analysed using linear mixed-effects models fitted by maximum likelihood, with a random intercept for infant and robust standard errors clustered at infant level. Postnatal age was represented by a restricted cubic spline with three fixed knots at DOL 6, 15 and 24. All models included sex, gestational age and randomization group. To distinguish persistent differences between SGA and AGA infants from differences in developmental patterns, two complementary models were fitted for each protein/cytokine. The first included an SGA main effect and a common age spline, estimating an age-adjusted SGA-AGA differences. The second additionally included interactions between SGA status and DOL. A two-degree-of-freedom Wald test then evaluated the SGA-by-age interaction. SGA-AGA contrasts from the interaction model were estimated at DOL 5, 10, 15, 20 and 25 and adjusted trajectories were evaluated on a daily grid from DOL 5 to 26. Estimates and pointwise 95% confidence intervals were reported on a log2 scale or as the SGA/AGA ratio. Benjamini-Hochberg correction was applied separately within the proteomic and cytokine assay families and separately for each model hypothesis. A false discovery rate (FDR) P_FDR_ < 0.05 was considered significant.

### Developmental proteomic clustering

To determine postnatal protein development, reference protein patterns over time were defined using AGA infants only. For this analysis, a protein required at least 100 positive measurements from at least 50 AGA infants and at least 10 measurements in each of the DOL windows 5-10, 11-17 and 18-26. Log2 abundance was regressed on the age spline, with the same covariate adjustment and standard errors clustered by infant. Proteins with a P_FDR_ < 0.05 for the joint age test and at least a 1.20-fold range between their maximum and minimum predicted abundance over DOL 5-25. Ward hierarchical clustering then grouped proteins by their developmental curve shapes on the log2 scale. Two-, three- and four-cluster partitions were generated, and the three-cluster partition was retained for subsequent comparisons. Cluster assignments were then held fixed when comparing AGA and SGA infants. For each sample, log2 values of cluster designated proteins were standardized using the AGA reference mean and standard deviation. The primary cluster score was the mean of the available standardized protein values, requiring at least 50% of cluster members to be observed. Cluster means were further standardized to the AGA score distribution. These scores were evaluated for impact of SGA and SGA-by-age interaction using the mixed-effects models described above.

### Pathway enrichment

Pathway enrichment analysis was used to assess whether proteins belonging to the same biological process tended to have higher or lower abundance in SGA infants. Proteins were linked to Gene Ontology Biological Process terms and Reactome pathways using their UniProt identifiers. All eligible proteins were included, regardless of their individual statistical significance in prior analyses. Proteins were ranked by the model coefficient divided by its standard error (the signed Wald statistic). Separate rankings were created for the overall SGA association and the estimated SGA–AGA differences at DOL 5, 10, 15, 20 and 25.

Only pathways containing at least five proteins within the corresponding ranking were tested. A weighted enrichment score assessed whether pathway members were concentrated toward the higher or lower end of the ranking, giving greater weight to proteins with larger absolute Wald statistics. Each pathway was compared with 1000 randomly selected protein sets of the same size. Enrichment scores were normalized against random-set scores with the same direction to obtain normalized enrichment scores (NES). Positive NES indicated enrichment toward higher protein estimates in SGA infants, and negative toward lower. Permutation P-values were calculated in the observed direction while FDR correction was applied separately to Gene Ontology and Reactome results. Age-specific results were corrected both separately at each age and jointly across all pathways and five ages. The joint correction was used to identify age-specific findings that remained significant after accounting for testing at multiple ages.

### Sensitivity analyses

To estimate if differences reflected the consequences of suspected infections a sensitivity analysis was performed. In this analysis, the protein/cytokine models were repeated after excluding samples collected on or after the first suspected infection. Samples collected before onset were retained even if the infant subsequently developed an infection and all samples from infants without a qualifying episode were retained. Protein/cytokine trajectories and FDR correction were recalculated after this sample restriction, using the same age range, spline knots and covariate adjustment. The same pathway enrichment procedure was specified for the sensitivity-model estimates using the same pathway annotations.

## Results

### Study population and sample availability

Cohort characteristics are shown in Figure 1A, clinical analyses included 229 infants, comprising 53 SGA infants (23.1%) and 176 AGA infants (76.9%). Within DOL 5–26, the proteomic dataset contained 551 samples from 224 infants, including 419 samples from 172 AGA infants and 132 samples from 52 SGA infants. The cytokine dataset contained 563 sample records, of which 428 were from 169 AGA infants and 135 from 51 SGA infants. Of the 1155 protein features assessed, 247 met the eligibility criteria for SGA comparisons while all cytokines were eligible. The number of infants contributing to individual models ranged from 194 to 224 for proteins and from 218 to 219 for cytokines. Baseline characteristics of the SGA and AGA infants included in the analysis have been published elsewhere^37,42^.

### Suspected infections during hospitalization

At least one suspected infection was recorded in 23 of 53 SGA infants (43.4%) and 49 of 176 AGA infants (27.8%, P_Fischer’s_ = 0.042). There were 101 suspected infection episodes in total, including 36 episodes among SGA infants and 65 among AGA infants. Median age at discharge was 86 days in the SGA group and 68.5 days in the AGA group. Kaplan–Meier curves, adjusted first-infection curves and mean cumulative infection counts are shown in Figure 1B. In the Cox model adjusted for gestational age, sex and randomization group, the hazard ratio for first infection in SGA relative to AGA infants was 1.85 (95% CI 1.12–3.07, P = 0.017). The corresponding hazard ratio in the recurrent-event model was 1.84 (95% CI 1.17–2.88, Figure 1C, P = 0.008). All tests met the proportional hazards assumption (P > 0.05).

### Plasma protein abundance in SGA and AGA infants

After covariate adjustment, 17 of 247 proteins differed between SGA and AGA infants across DOL 5-25 at an P_FDR_ < 0.05 (Figure 2A). Eleven proteins had higher and six had lower relative abundance in SGA infants (Figure 2B). Higher-abundance proteins included the immune related proteins leucine-rich alpha-2-glycoprotein 1 (LRG1: ratio 1.76, P_FDR_ = 0.009), the acute-phase protein alpha-1-acid glycoprotein 1 (ORM1: 1.52, P_FDR_ = 0.001), lipopolysaccharide-binding protein (LBP: 1.44, P_FDR_ = 0.004), complement regulator C4b-binding protein alpha chain (C4BPA: ratio 1.48, P_FDR_ < 0.001) along with S100A9, a component of calprotectin (ratio 1.44, P_FDR_ = 0.030). The only immune related protein with lower abundance in SGA infants was complement factor D (CFD: ratio 0.82, P_FDR_ = 0.014).

**Figure 2.**
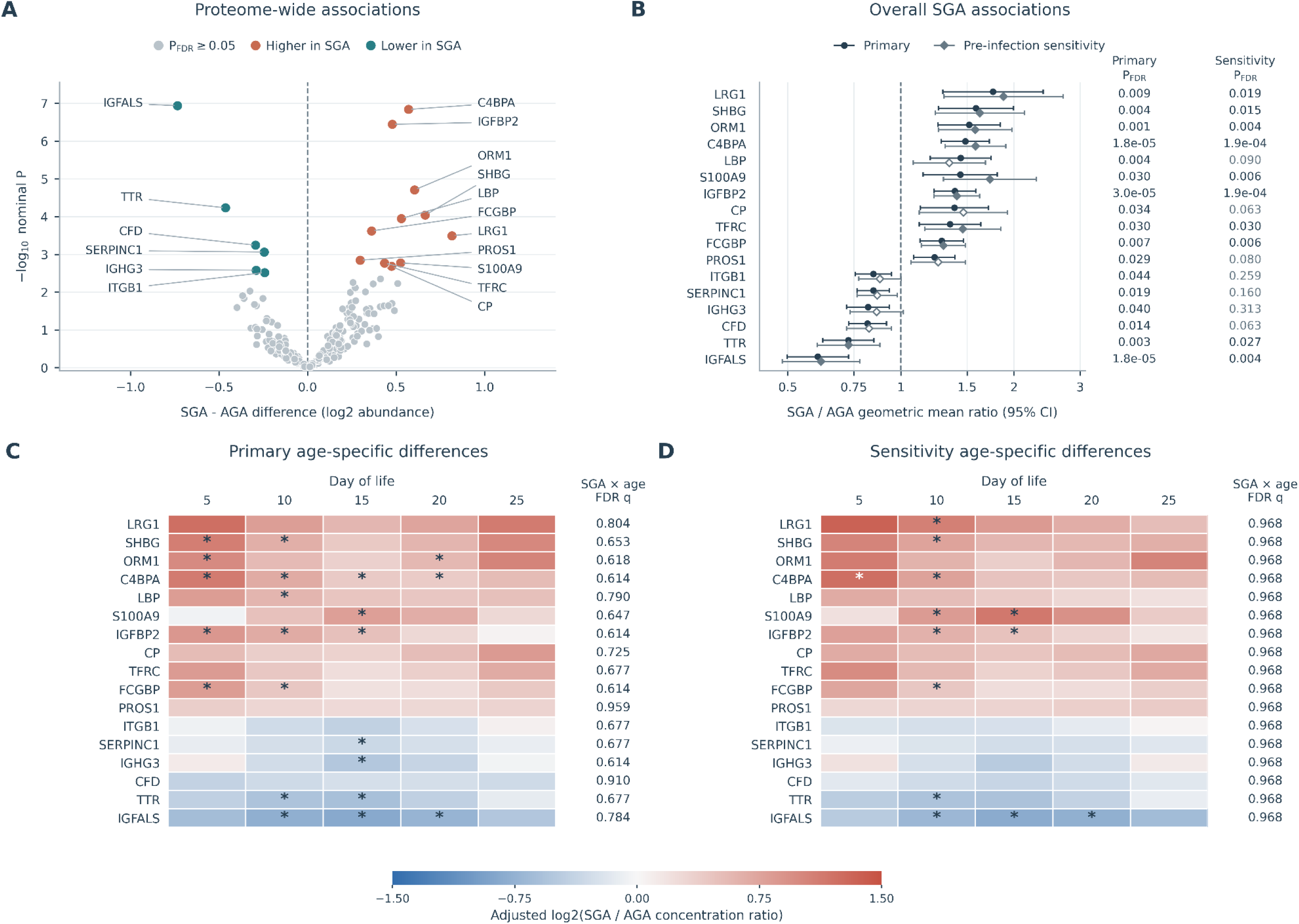
Plasma proteomic differences between SGA and AGA infants. (A) Volcano plot of 247 proteins; coloured points indicate overall P_FDR_ < 0.05. (B) Overall concentration ratios and 95% confidence intervals for the 17 primary hits. Circles indicate primary and diamonds sensitivity estimates; filled symbols indicate FDR significance. (C, D) Age-specific log2 SGA-to-AGA ratios in the primary and sensitivity analyses. Stars indicate P_FDR_ < 0.05 after correction separately at each age across eligible proteins.

Among proteins involved in IGF binding and transport, IGF-binding protein 2 (IGFBP2) was higher in SGA infants (ratio 1.39, P_FDR_ < 0.001), while the acid-labile subunit of the IGF-binding complex was lower (IGFALS, ratio 0.60, P_FDR_ < 0.001). Likewise, sex hormone-binding globulin was higher (SHBG, ratio 1.58, P_FDR_ = 0.004), and transthyretin (TTR), a transport protein for thyroid hormone and retinol-binding protein, was lower (TTR: ratio 0.73, P_FDR_ = 0.003). The iron-related proteins ceruloplasmin (CP) and transferrin receptor 1 (TFRC) were also higher, with ratios of 1.39 (P_FDR_ = 0.034) and 1.35 (P_FDR_ = 0.030), respectively.

The anticoagulant protein S (PROS1) was higher in SGA infants (ratio 1.23, P_FDR_ = 0.029), whereas antithrombin (SERPINC1) was lower (ratio 0.84, P_FDR_ = 0.019). Other differences comprised higher IgG Fc-binding protein (FCGBP: ratio 1.28, P_FDR_ = 0.007), lower immunoglobulin heavy constant gamma 3 (IGHG3: ratio 0.82, P_FDR_ = 0.040), and lower integrin beta-1 (ITGB1), a cell adhesion protein (ratio 0.85, P_FDR_ = 0.044).

After excluding samples collected on or after the first suspected infection, 427 proteomic samples from 181 infants remained within the analytical age window, representing a reduction of 124 of 551 samples (22.5%). This restricted dataset comprised 341 AGA and 86 SGA samples. In this sensitivity analysis, 240 proteins met the eligibility criteria and 15 had an SGA main-effect P_FDR_ < 0.05. All 17 proteins identified in the primary analysis retained the same direction of association, and 10 remained FDR-significant (Figure 2B). Thus, five additional proteins met the FDR threshold: the glycolytic enzyme phosphoglycerate kinase 1 (PGK1: ratio 1.60, P_FDR_ = 0.004), complement component 9 (C9: ratio 1.76, P_FDR_ = 0.030), filamin A (FLNA: ratio 1.60, P_FDR_ = 0.046), tropomyosin alpha-4 chain (TPM4: ratio 1.68, P_FDR_ = 0.030), and extracellular matrix protein 1 (ECM1: ratio 1.30, P_FDR_ = 0.031).

No protein had an SGA-by-age interaction at P_FDR_ < 0.05 in either the primary or sensitivity analysis, suggesting overall protein abundance trajectories did not differ between SGA and AGA infants. Individual trajectories of the significantly different proteins are shown in Supplementary Figure 1. However, several SGA–AGA differences were significant at specific ages after FDR correction performed separately at each age across all eligible proteins. Among the 17 proteins with significant overall associations in the primary analysis, five, seven, seven and three had significant age-specific differences at DOL 5, 10, 15 and 20, respectively while none were significant at DOL 25 (Figure 2C). In the sensitivity analysis, the corresponding numbers among these same 17 proteins were one, eight, three, one and zero (Figure 2D). For example, the estimated SGA–AGA difference in S100A9 was largest around DOL 15, with a ratio 1.73 in the primary analysis, (P_FDR_ = 0.008) and 2.20 in the sensitivity analysis (P_FDR_ = 0.002). S100A9 was also higher in SGA infants at DOL 10 in the sensitivity analysis (ratio 1.77, P_FDR_ = 0.022).

### Circulating cytokines and chemokines

Three of 29 cytokines or chemokines had higher adjusted concentrations in SGA infants at (P_FDR_ < 0.05) (Figure 3A). The SGA/AGA ratio was 1.74 for IL-6 (P_FDR_ = 0.017), 1.26 for MCP-

**Figure 3.**
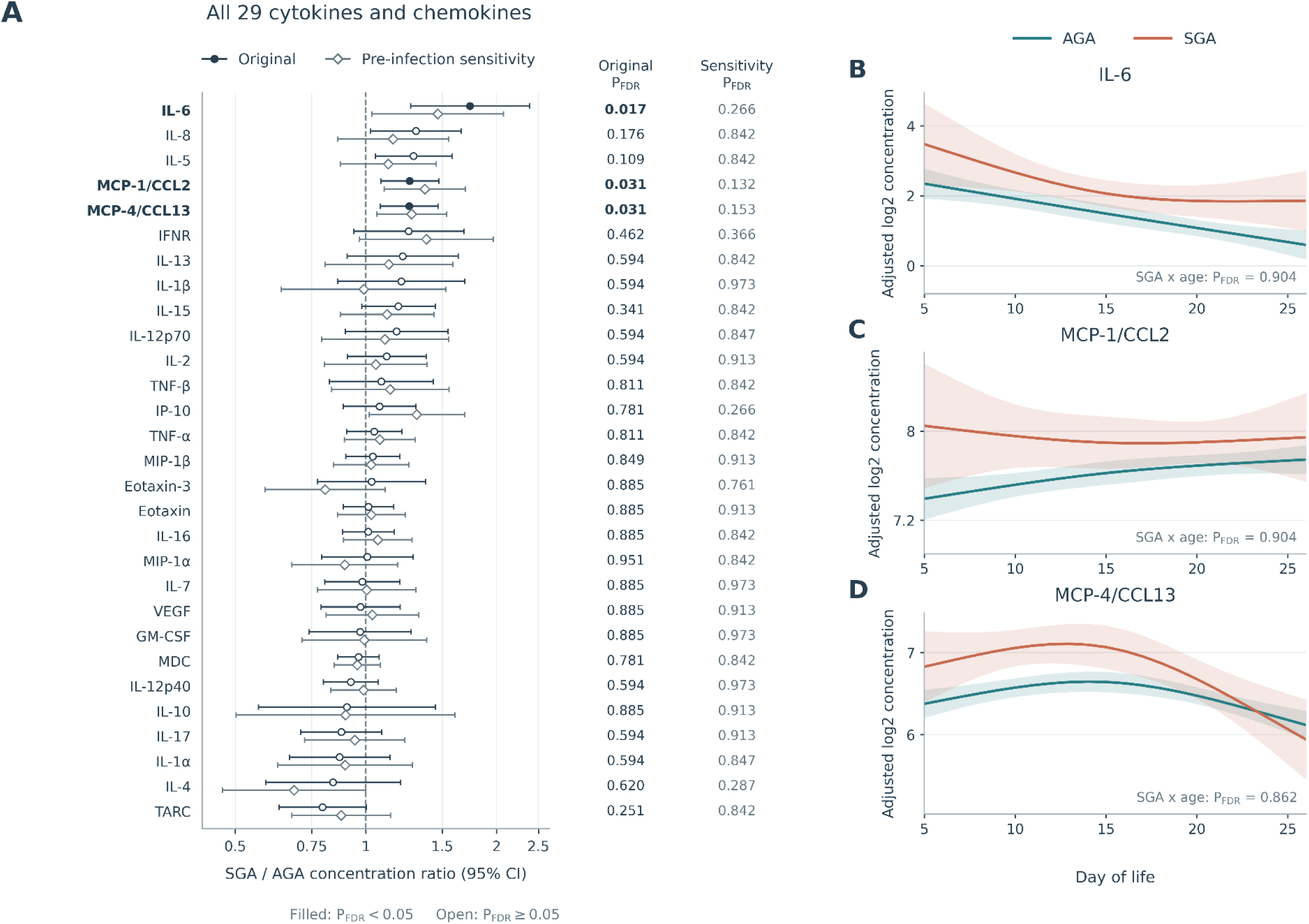
Cytokine and chemokine profiles in SGA and AGA infants. (A) Adjusted SGA/AGA concentration ratios and 95% confidence intervals for all 29 markers in the original (circles) and pre-infection sensitivity (diamonds) analyses. Filled symbols indicate (P_FDR_ < 0.05). (B–D) Adjusted log2 concentration trajectories for IL-6, MCP-1/CCL2 and MCP-4/CCL13, respectively, in AGA (teal) and SGA (orange) infants with 95% confidence intervals; annotated. P_FDR_ values refer to SGA-by-age interactions.

1/CCL2 (P_FDR_ = 0.031), and 1.26 for MCP-4/CCL13 (P_FDR_ = 0.031). In the pre-infection sensitivity analysis, all 29 cytokines or chemokines remained eligible, but none had an SGA main-effect P_FDR_ < 0.05 (Figure 3A). The ratios remained positive for IL-6 (1.46, P_FDR_ = 0.266), MCP-1/CCL2 (1.37, P_FDR_ = 0.132), and MCP-4/CCL13 (1.27, P_FDR_ = 0.153).

However, no SGA-by-age interaction passed the FDR threshold in either the primary or sensitivity analysis. Adjusted trajectories of these three significant markers are shown in Figure 3B–D. The age-specific SGA–AGA contrasts for all 29 cytokines in the primary and sensitivity analyses are likewise shown in Supplementary Figure 2. After FDR correction separately at each age, only MCP-4/CCL13 at DOL 10 was significant in the primary analysis (P_FDR_ = 0.004) while none were significant in the sensitivity analysis.

### Developmental proteomic clusters

To identify patterns of postnatal plasma proteome development, we first analysed the protein trajectories using AGA infants as the reference group. Developmental proteomic clusters were derived using 419 samples collected from 172 AGA infants between DOL 5 and 26. This yielded 410 proteins with sufficient data, of which 110 were associated with age (P_FDR_ < 0.05) and showed at least a 1.20-fold difference between their lowest and highest predicted abundance over DOL 5–26. These proteins formed three clusters: declining abundance (cluster 1, comprising 29 proteins), an early increase that slowed with age (cluster 2, comprising 65 proteins), and a later increase following an initially flatter period (cluster 3, comprising 16 proteins, Figure 4A). Cluster 1 included immunoglobulin chains, haemoglobin subunits, metabolic enzymes such as transketolase (TKT) and triosephosphate isomerase (TPI1), and immune-related proteins including LBP and S100A9. Cluster 2 included complement components and regulators, apolipoproteins, and extracellular matrix proteins, including fibronectin and several collagens. Cluster 3 included fibrinogen chains (FGA, FGB and FGG), other coagulation proteins such as prothrombin (F2) and factor XII (F12), and extracellular matrix proteins including COL1A1, COL3A1 and fibulin-1 (FBLN1). The complete protein membership of each cluster is provided in Supplementary Table 1.

**Figure 4.**
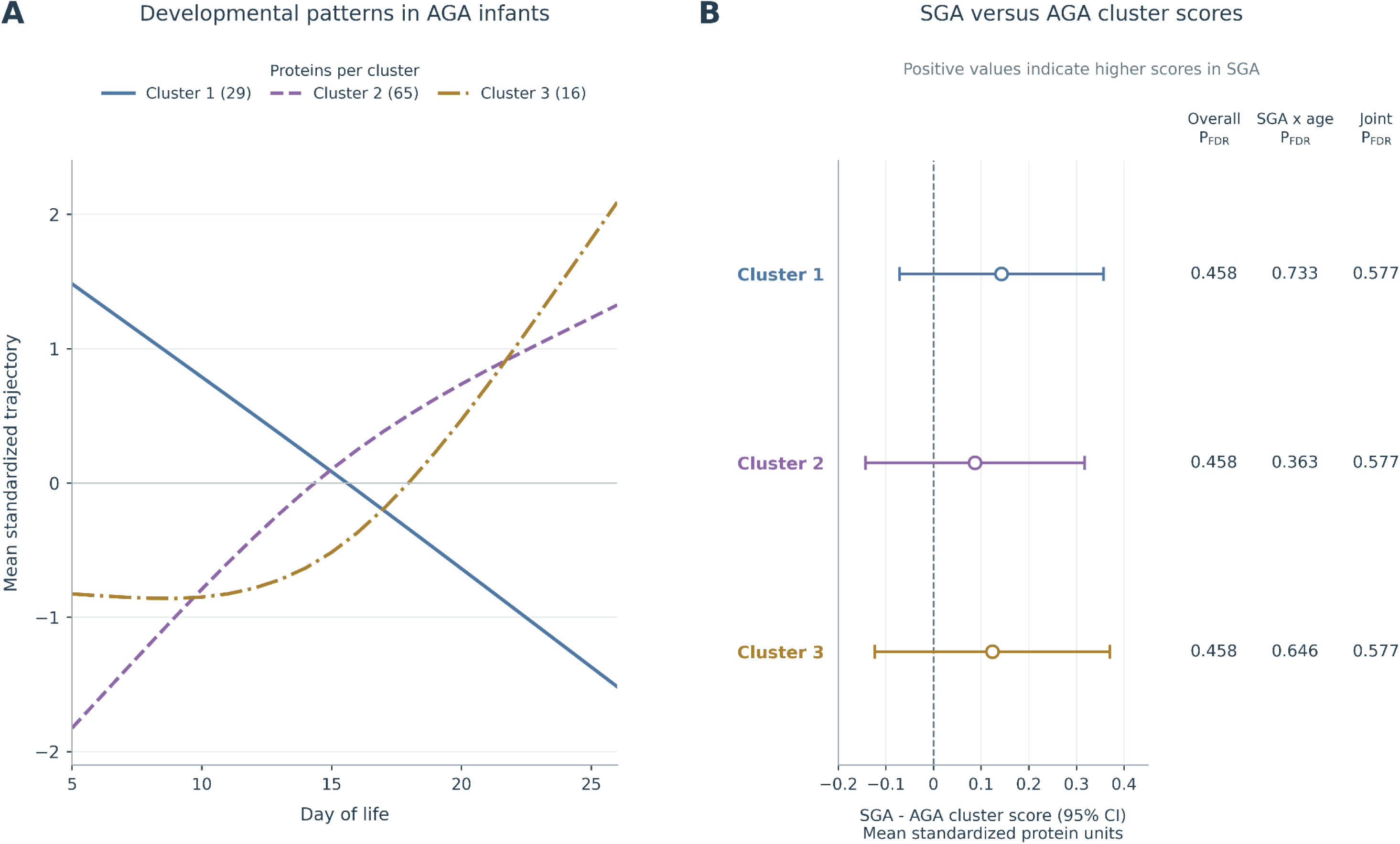
Developmental proteomic clusters and SGA–AGA comparisons. (A) Mean standardized developmental trajectories in AGA infants for three clusters containing 29, 65 and 16 proteins. (B) Adjusted SGA-minus-AGA differences in mean cluster scores with 95% confidence intervals. Clusters were defined in AGA infants and applied unchanged to both groups. Scores average log2 protein abundances standardized to the AGA reference. Columns report FDR-adjusted P values for overall group differences, SGA-by-age interactions, and joint tests of differences in score level or change with age. FDR correction was applied across the three clusters for each test.

The same protein clusters were then compared between SGA and AGA infants. Each cluster score represented the average standardized abundance of its proteins. The adjusted SGA–AGA differences were 0.14 for cluster 1 (95% CI −0.07 to 0.36), 0.09 for cluster 2 (95% CI −0.14 to 0.32), and 0.12 for cluster 3 (95% CI −0.12 to 0.37). None of these overall differences was FDR-significant (PFDR = 0.458 for all three clusters, Figure 4B). Likewise, no cluster had an FDR-significant SGA-by-age interaction (P_FDR_ = 0.363–0.733). Joint tests assessing whether SGA was associated with either the score or its change with age were also non-significant (P_FDR_ = 0.577 for all three clusters).

### Protein pathway enrichment

The overall enrichment analysis included 737 GO Biological Process terms and 195 Reactome pathways, using the 247-protein ranking. Overall, 37 GO Biological Process terms and 41 Reactome pathways met the P_FDR_ < 0.05 threshold. These terms however corresponded to 5 distinct sets of measured proteins in GO and 18 in Reactome, with substantial overlap among some sets. For example, 23 significant GO terms, including glycolytic process, mapped to the same seven measured proteins. Figure 5A shows representative pathways across the main metabolic and immune pathways, while supplementary table 2 lists all significant pathways.

**Figure 5.**
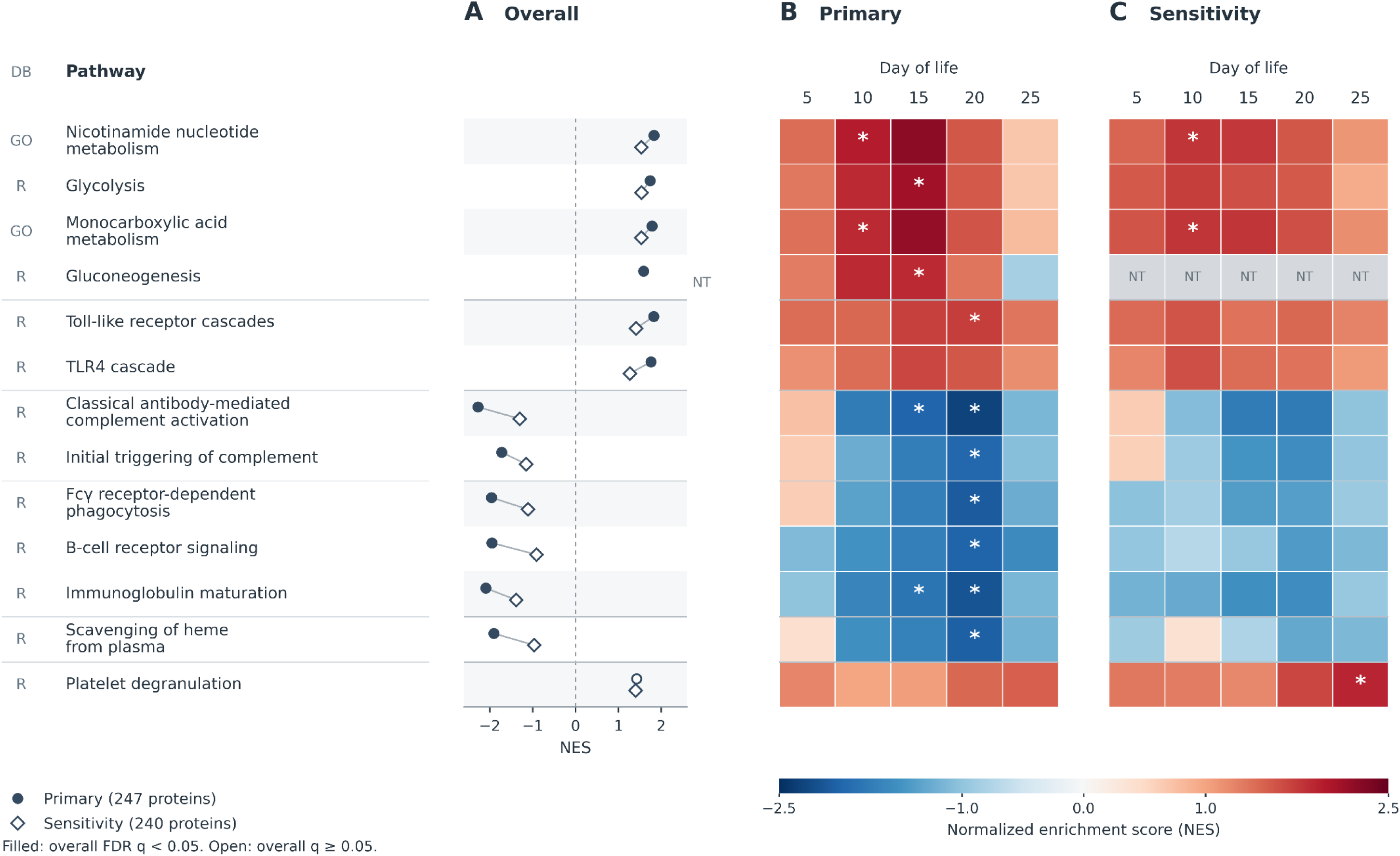
Overall and age-specific pathway enrichment in SGA versus AGA infants. (A) Overall normalized enrichment scores (NES) for primary (circles) and sensitivity (diamonds) analyses, filled symbols indicate P_FDR_ < 0.05. (B, C) Age-specific NES for primary and sensitivity analyses, respectively. Positive NES indicates enrichment toward higher SGA protein estimates; grey indicates fewer than five measured proteins. Sensitivity analyses excluded samples collected on or after the first qualifying infection. Cells marked with “*” indicates P_FDR_ < 0.05 for that day. No age-specific result passed FDR correction across all five ages.

The significant GO terms all had positive NES and mainly described metabolic processes, including nicotinamide nucleotide metabolism (NES 1.83, P_FDR_ = 0.032), glycolysis (NES 1.74, P_FDR_ = 0.032), and monocarboxylic acid metabolism (NES 1.78, P_FDR_ = 0.045). Again, several terms contained overlapping protein sets as nicotinamide nucleotide metabolism and shared 7/8 proteins with glycolysis. Among Reactome pathways, 14 had positive and 27 had negative NES. Positive enrichment included glycolysis, gluconeogenesis, Toll-like receptor cascades, and TLR4 signalling. Negative enrichment included complement activation, immunoglobulin maturation, Fc-gamma receptor-dependent phagocytosis, B-cell receptor signalling, and scavenging of haem from plasma. Representative overall results are shown in Figure 5A. In the primary analysis, the selected metabolic pathways generally showed their strongest positive enrichment around DOL 10–15, whereas complement and antibody-related pathways showed their most negative scores around DOL 15–20 (Figure 5B). None remained significant after correction across all five ages.

After excluding samples collected on or after the first qualifying infection, the sensitivity analysis included 240 proteins, 714 GO terms, and 185 Reactome pathways. None of the overall pathways passed FDR correction. All 77 previously significant pathways that remained eligible retained the same enrichment direction, but their NES were closer to zero (Figure 5A). The NES for nicotinamide nucleotide metabolism remained positive (1.54, P_FDR_ = 0.205). Gluconeogenesis was no longer eligible because fewer than five measured proteins remained. The sensitivity analysis retained several of the primary age-specific patterns, although enrichment was generally weaker for complement and antibody-related pathways (Figure 5C). Still, no age-specific pathway passed correction across all five ages.

Protein-level estimates for selected pathways are shown in Supplementary Figure 3. Most measured members of nicotinamide nucleotide metabolism and glycolysis had higher estimated concentrations in SGA infants in both analyses (Supplementary Figure 3A). Within the Toll-like receptor pathway, LBP and CD14 had higher estimates across the five ages, while S100A9 showed its largest difference around DOL 15 (Supplementary Figure 3B). Several complement components and immunoglobulin features had lower estimates in SGA infants around DOL 10– 20 (Supplementary Figure 3C).

## Discussion

In this cohort of very preterm infants, SGA was associated with higher hazards of first and recurrent suspected infection and with differences in circulating inflammatory, immune and metabolic proteins over the first weeks of life. Seventeen proteins and three cytokines differed between SGA and AGA infants, while no SGA-by-age interactions remained significant after FDR correction. Therefore, despite differences in individual protein and cytokine levels, we found no clear differences in their age-related trajectories between SGA and AGA infants. Similarly, the three developmental protein clusters showed comparable age-related patterns, suggesting that differences in protein levels do not reflect a “delay” in postnatal proteome maturation. Likewise, a previous study similarly identified 69 proteins that were higher or lower in SGA infants but increased or decreased similarly with postnatal age in both groups^26^. However, whether developmental differences emerge or become more pronounced beyond the first postnatal weeks remains unexplored.

It was however evident that SGA infants showed signs of systemic inflammation with higher IL-6, CCL2 and CCL13, together with increased ORM1, S100A9, LBP and LRG1. Importantly, these differences were not confined to samples collected after recognized infection as all 17 protein associations retained their direction after infection-based censoring, while ten remained FDR-significant and the cytokine estimates remained positive. These findings agree with previous reports of elevated inflammatory markers during the first postnatal weeks in growth-restricted preterm infants^43,44^. They also overlap with the immune-related proteomic differences previously reported, including C4BPA and LRG1^26^. This inflammatory state may coexist with reduced antimicrobial defence. Higher C4BPA, a complement regulator, alongside lower complement factor D and IGHG3 and negative enrichment of complement-related pathways, suggests changes that could impair opsonization and bacterial clearance. Consistent with this, SGA preterm infants have been reported to have fewer circulating neutrophils and reduced cytokine release following bacterial stimulation^7^. We have similarly previously shown persistent differences in immune cell counts, impaired phagocytosis and infection resistance over the first 3 weeks of life in growth-restricted preterm pigs^45,46^. Likewise, the pathway enrichment analysis found several pathways associated with adaptive immune responses to be downregulated, potentially also contributing to the increased infection risk observed. Downregulation of these pathways may be caused by less maternal transfer of immunoglobulin G during fetal growth restriction^47,48^. Likewise, whether the presence of inflammation in SGA infants reflect prenatal pathology is unknown in this population. The protein findings further suggest that SGA-associated immune differences occur alongside altered regulation of energy metabolism. Enrichment of glycolysis, gluconeogenesis and nicotinamide nucleotide metabolism indicate that cellular energy pathways are affected. Earlier proteomic studies likewise identified differences in lipid-metabolic and redox proteins in growth-restricted newborns^15,25^. Higher IGFBP2 and lower IGFALS in our study additionally point to altered regulation of circulating IGF-1. These findings complement our previous findings, which reported lower plasma IGF-1 and leptin with higher glucagon and glucose levels in the same SGA infants^49^. Higher glucagon could favour hepatic glucose production, while changes in IGF-1 signalling may influence growth and nutrient utilization. Together, the endocrine and proteomic findings suggest altered regulation of glucose metabolism in SGA infants during early postnatal life. This supports observations that SGA infants are more prone to hypoglycaemia in the immediate postnatal period, but at higher risk of hyperglycaemia later^50,51^. Weight-adjusted resting energy expenditure has been reported to be similar or elevated in SGA preterm infants^52,53^.

However, growth-restricted infants are smaller and have altered body composition, leaving them with less metabolic reserve to draw on during fasting or infection^10–12^.

Together, the immune and metabolic findings may reflect related aspects of altered postnatal adaptation in SGA infants. Higher concentrations of selected inflammatory markers, together with differences in proteins involved in glucose metabolism as well as glucose regulatory hormones raise the possibility that immune activation is not adequately coordinated with the metabolic requirements of effective host defence. Effective antimicrobial responses require specific metabolic adaptations in immune cells, including the redirection of glucose through oxidative and glycolytic pathways to support efficient pathogen killing^54,55^. Our other experiments in preterm pigs with clinically relevant bloodstream infections show that increased glucose provision can promote glycolysis and inflammation while impairing bacterial clearance, illustrating that greater inflammatory activation does not necessarily confer better protection against infection^56,57^. Likewise, metabolic regulation of host defence also extends beyond immune cells, as hepatic oxidative metabolism has been associated with reduced systemic inflammation and improved bacterial clearance^56,58–60^. Limited metabolic reserves or altered substrate utilization could therefore leave SGA infants less able to meet the demands of an effective immune response, allowing inflammation without a corresponding improvement in pathogen clearance.

### Strengths and limitations

Strengths of this study include repeated sampling, complementary proteomic and cytokine measurements, and modelling of actual postnatal age to separate differences in circulating levels from differences in developmental trajectories. Cytokines are typically below detection range of mass spectrometry based analysis of biofluids. Although SGA does not distinguish constitutionally small infants from those with pathological foetal growth restriction, it is a widely used clinical classification that identifies infants at increased risk of adverse outcomes. Our findings are therefore relevant to this group, even though the lack of antenatal growth measurements prevents us from determining whether the differences reflect pathologically impaired foetal growth. The study is further limited by the absence of samples at birth, relatively few observations per infant, a modest SGA subgroup and the fact that analyses were restricted to proteins with sufficient coverage. Further it is important to emphasize that circulating protein levels and pathway enrichment identify biological processes associated with SGA but do not establish their tissue of origin, metabolic activity or functional consequences. Lastly, we adjusted for a focused set of clinically relevant covariates to account for key developmental and treatment-related differences without adding unnecessary model complexity.

## Conclusion

Overall, being SGA was associated with a higher risk of clinically suspected infection and differences in circulating inflammatory and metabolic proteins during the early postnatal weeks, without evidence of broadly altered protein trajectories. The persistence of several protein associations after removing samples occurring after suspected infections, suggests that these differences are not solely consequences of the suspected infections. Likewise, altered immune regulation and glucose metabolism may contribute to infection vulnerability of SGA infants, warranting further studies linking circulating protein profiles with functional immune responses and metabolic regulation.

## Data Availability

The mass spectrometry data and unfiltered search output are deposited and publically available in the ProteomeXchange Consortium via PRIDE under accession PXD053348. Patient level data not available due to GDRP.

## Funding

The FortiColos trial was funded by Innovation Fund Denmark (Grant nr: 6150-00004B). OB was supported by the BRIDGE–Translational Excellence Programme (bridge.ku.dk) at the Faculty of Health and Medical Sciences, University of Copenhagen, funded by the Novo Nordisk Foundation (Grant No. NNF23SA0087869 and NNF20SA00643). AS was supported by a grant from the Danish Agency of Higher Education and Science to establish the PLATO research infrastructure: Danish National Mass Spectrometry Platform for Proteomics and Biomolecular Imaging (grant no. 5229-00012B, www.sdu.dk/PLATO).

## Conflicts of interest

University of Copenhagen holds a patent on the use of bovine colostrum for human infants (PCT/DK2013/050,184) in collaboration with Biofiber Damino that is given a license option. PTS is listed as sole inventor but has declined any share of potential revenue arising from commercial exploitation of the patent. The remaining authors declare no conflicts of interest or financial relationships relevant to this article.

## Contributions

OB and DNN conceived the current study. OB and PJ performed the data analysis. PTS, LA and GZ conducted the trial. AS contributed to the collection of mass spectrometry data. GZ, PTS and AS contributed to funding acquisition. OB wrote the first draft and all authors approved the final version of the manuscript.

## Acknowledgements

We would like to acknowledge all children and parents that participated in the trial. Without their willingness to participate in science, none of this would be possible. We also thank all the staff at the participating neonatal departments for their dedication in carrying out the trial. Azra Leto is acknowledged for participation in the proteomic data collection.

## Notes

### Clinical Trial

NCT03537365

### Author Declarations

The trial was approved by the Regional Scientific Ethical Committee of Southern Denmark (S-20130010 and S-20170095) and the Danish Data Protection Agency (17/33672). Written informed consent was obtained from parents or legal guardians before enrolment, and the study was conducted in accordance with the Declaration of Helsinki.

