## Supplemental Figures and Tables for "Infection risk and plasma proteome trajectories in very preterm infants born small for gestational age"

**Supplementary Data**
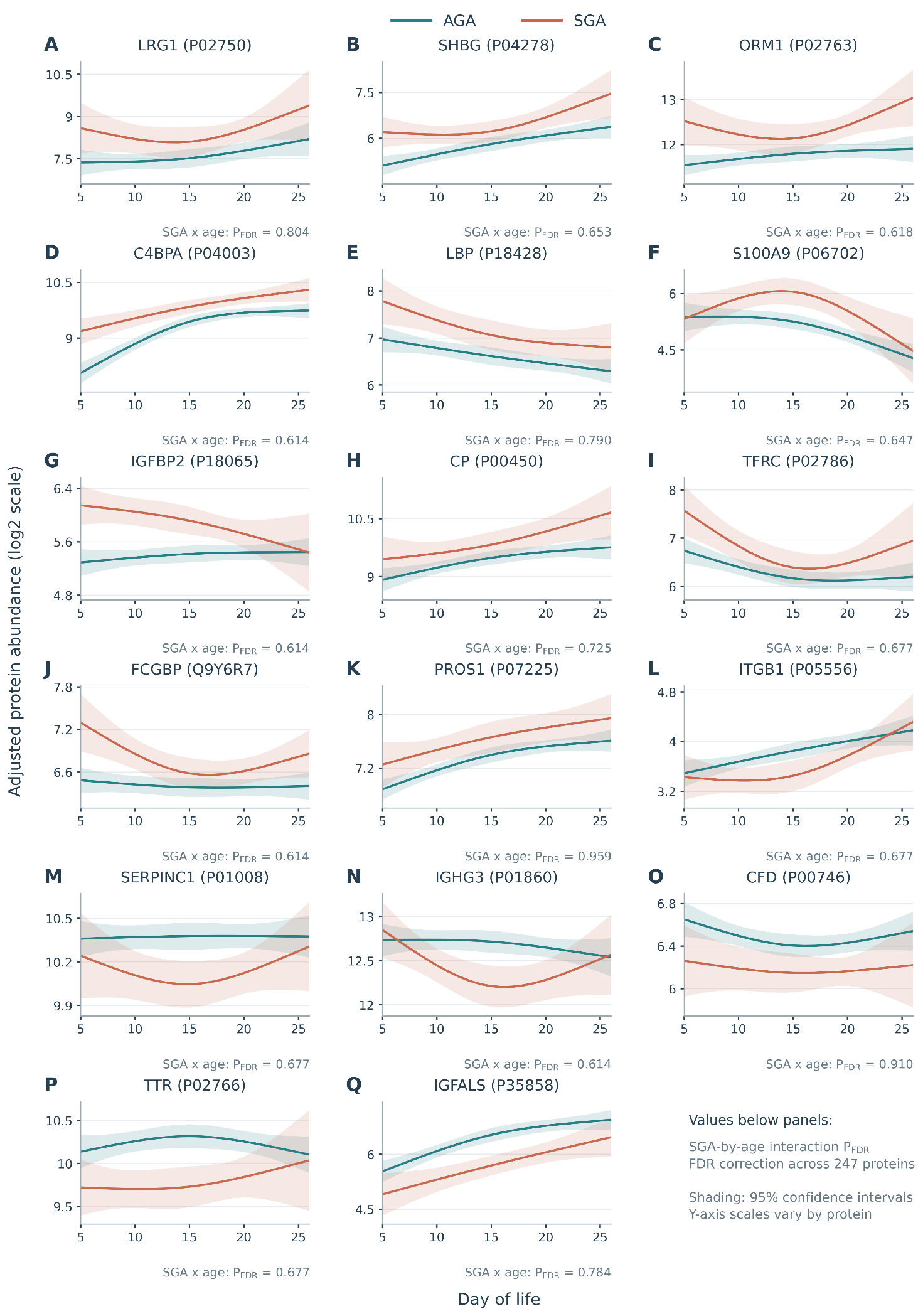

**Supplementary Figure 1. Postnatal trajectories of plasma proteins associated with SGA status.** Panels A–Q show the 17 proteins with an overall SGA–AGA difference at (P_FDR_ < 0.05) in the primary analysis. Lines show adjusted mean log2 protein abundance in AGA (teal) and SGA (orange) infants from days of life 5–26 with 95% confidence intervals. Protein identities are indicated by gene symbols and UniProt accessions. Values below each panel indicate the P_FDR_ for the SGA-by-age interaction.

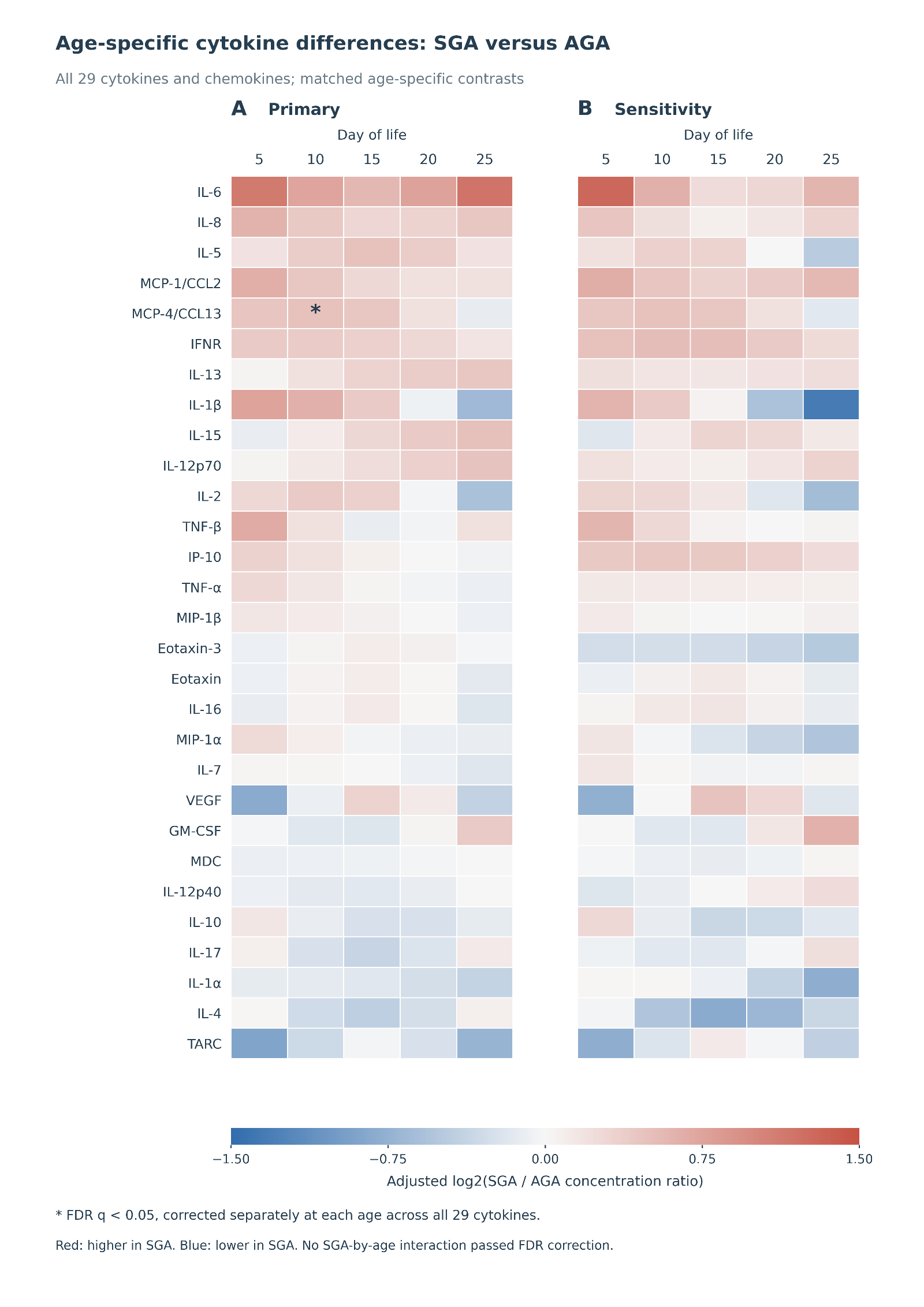

**Supplementary Figure 2. Age-specific cytokine differences between SGA and AGA infants.** (A, B) Adjusted log2 SGA-to-AGA concentration ratios in the primary and sensitivity analyses. Red indicates higher and blue lower estimated concentrations in SGA. Stars indicate P_FDR_ < 0.05, at each age across all 29 cytokines. No SGA-by-age interaction passed FDR correction.

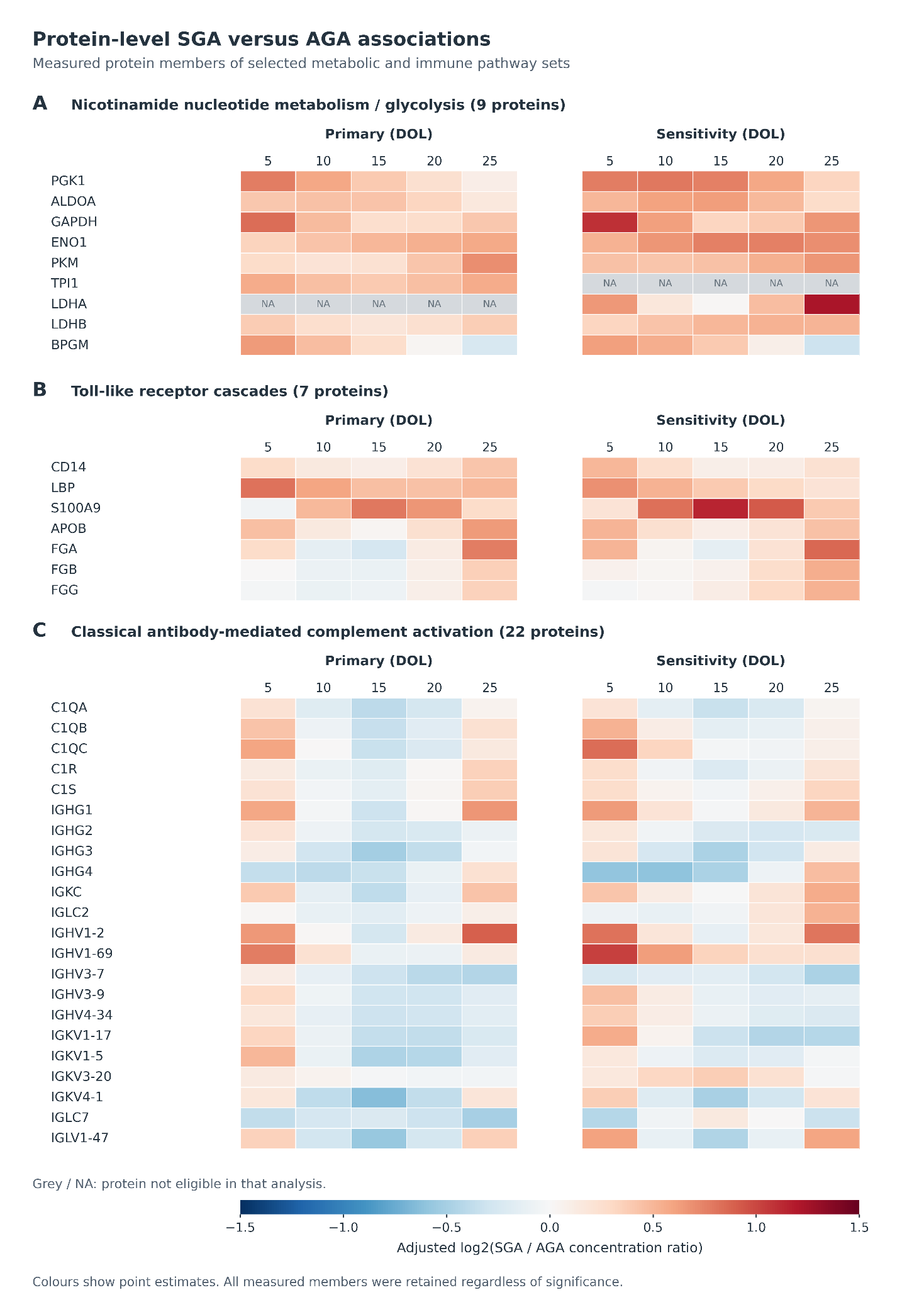

**Supplementary Figure 3. Protein-level SGA–AGA associations within selected pathway sets**. Adjusted log2 SGA-to-AGA concentration ratios at DOL 5–25 for the primary and sensitivity analyses: (A) the union of nicotinamide nucleotide metabolism and glycolysis; (B) Toll-like receptor cascades; and (C) classical antibody-mediated complement activation. All measured members eligible in either analysis are included, regardless of significance. Red indicates higher and blue lower estimated concentrations in SGA; grey indicates ineligibility.

**Supplementary Table 1.** Plasma protein cluster membership and changes in abundance from postnatal day 5 to 26 in appropriate-for-gestational-age preterm infants

| **Cluster** | **UniProt ID** | **Protein name** | **Ratio** | **P_FDR_** |
| --- | --- | --- | --- | --- |
| 1 | P02771 | Alpha-fetoprotein | 0.34 | <0.001 |
| 1 | Q13740 | CD166 antigen | 0.82 | <0.001 |
| 1 | P07738 | Bisphosphoglycerate mutase | 0.59 | 0.006 |
| 1 | P04040 | Catalase | 0.52 | <0.001 |
| 1 | P20930 | Filaggrin | 0.24 | <0.001 |
| 1 | P69905 | Hemoglobin subunit alpha | 0.64 | 0.006 |
| 1 | P02008 | Hemoglobin subunit zeta | 0.54 | 0.001 |
| 1 | P24592 | Insulin-like growth factor-binding protein 6 | 0.72 | 0.015 |
| 1 | P01859 | Immunoglobulin heavy constant gamma 2 | 0.70 | <0.001 |
| 1 | P01817 | Immunoglobulin heavy variable 2-5 | 0.52 | 0.006 |
| 1 | P01780 | Immunoglobulin heavy variable 3-7 | 0.52 | <0.001 |
| 1 | A0A0B4J1Y9 | Immunoglobulin heavy variable 3-72 | 0.58 | 0.004 |
| 1 | A0A0B4J1V6 | Immunoglobulin heavy variable 3-73 | 0.72 | 0.009 |
| 1 | P0DOY2 | Immunoglobulin lambda constant 2 | 0.56 | <0.001 |
| 1 | A0A075B6J9 | Immunoglobulin lambda variable 2-18 | 0.35 | 0.015 |
| 1 | P18428 | Lipopolysaccharide-binding protein | 0.60 | 0.001 |
| 1 | Q14766 | Latent-transforming growth factor beta-binding protein 1 | 0.62 | 0.003 |
| 1 | Q7Z7M0 | Multiple epidermal growth factor-like domains protein 8 | 0.78 | 0.021 |
| 1 | Q16819 | Meprin A subunit alpha | 0.62 | 0.009 |
| 1 | Q13201 | Multimerin-1 | 0.77 | 0.048 |
| 1 | P32119 | Peroxiredoxin-2 | 0.53 | <0.001 |
| 1 | P07998 | Ribonuclease pancreatic | 0.65 | 0.003 |
| 1 | Q9Y6N7 | Roundabout homolog 1 | 0.61 | 0.015 |
| 1 | P06702 | Protein S100-A9 | 0.47 | <0.001 |
| 1 | Q13228 | Methanethiol oxidase | 0.53 | 0.003 |
| 1 | P02786 | Transferrin receptor protein 1 | 0.63 | <0.001 |
| 1 | P29401 | Transketolase | 0.53 | <0.001 |
| 1 | P60174 | Triosephosphate isomerase | 0.68 | 0.048 |
| 1 | P19320 | Vascular cell adhesion protein 1 | 0.82 | 0.028 |
| 2 | P01023 | Alpha-2-macroglobulin | 1.61 | <0.001 |
| 2 | Q15848 | Adiponectin | 1.91 | <0.001 |
| 2 | P43652 | Afamin | 1.86 | <0.001 |
| 2 | Q9HDC9 | Adipocyte plasma membrane-associated protein | 1.33 | <0.001 |
| 2 | P02647 | Apolipoprotein A-I | 1.83 | 0.012 |
| 2 | P06727 | Apolipoprotein A-IV | 1.69 | 0.003 |
| 2 | P02654 | Apolipoprotein C-I | 1.40 | 0.018 |
| 2 | P02749 | Beta-2-glycoprotein 1 | 1.43 | 0.048 |
| 2 | O14791 | Apolipoprotein L1 | 2.58 | <0.001 |
| 2 | O95445 | Apolipoprotein M | 1.33 | 0.047 |
| 2 | O75882 | Attractin | 1.45 | 0.007 |
| 2 | Q9BXJ4 | Complement C1q tumor necrosis factor-related protein 3 | 1.84 | <0.001 |
| 2 | P04003 | C4b-binding protein alpha chain | 3.07 | <0.001 |
| 2 | P20851 | C4b-binding protein beta chain | 2.05 | <0.001 |
| 2 | P07357 | Complement component C8 alpha chain | 1.36 | <0.001 |
| 2 | P07358 | Complement component C8 beta chain | 2.01 | <0.001 |
| 2 | P07360 | Complement component C8 gamma chain | 1.82 | <0.001 |
| 2 | P02748 | Complement component C9 | 1.95 | 0.012 |
| 2 | P08603 | Complement factor H | 1.34 | 0.021 |
| 2 | Q99715 | Collagen alpha-1(XII) chain | 1.41 | 0.012 |
| 2 | P08123 | Collagen alpha-2(I) chain | 2.15 | <0.001 |
| 2 | P12109 | Collagen alpha-1(VI) chain | 1.57 | <0.001 |
| 2 | P12111 | Collagen alpha-3(VI) chain | 1.46 | <0.001 |
| 2 | P00450 | Ceruloplasmin | 1.78 | 0.001 |
| 2 | P15169 | Carboxypeptidase N catalytic chain | 1.57 | 0.001 |
| 2 | Q12805 | EGF-containing fibulin-like extracellular matrix protein 1 | 1.35 | 0.041 |
| 2 | P00488 | Coagulation factor XIII A chain | 1.59 | 0.012 |
| 2 | Q9UGM5 | Fetuin-B | 2.08 | 0.008 |
| 2 | P02751 | Fibronectin | 2.65 | <0.001 |
| 2 | Q92820 | Gamma-glutamyl hydrolase | 1.57 | 0.001 |
| 2 | Q04756 | Hepatocyte growth factor activator serine protease | 1.99 | <0.001 |
| 2 | P00739 | Haptoglobin-related protein | 1.65 | <0.001 |
| 2 | P02790 | Hemopexin | 2.37 | 0.001 |
| 2 | P04196 | Histidine-rich glycoprotein | 4.63 | <0.001 |
| 2 | P35858 | Insulin-like growth factor-binding protein complex acid labile subunit | 2.60 | <0.001 |
| 2 | P01876 | Immunoglobulin heavy constant alpha 1 | 15.34 | <0.001 |
| 2 | P01877 | Immunoglobulin heavy constant alpha 2 | 7.13 | <0.001 |
| 2 | P01871 | Immunoglobulin heavy constant mu | 1.61 | 0.018 |
| 2 | P05556 | Integrin beta-1 | 1.59 | <0.001 |
| 2 | P19827 | Inter-alpha-trypsin inhibitor heavy chain H1 | 1.34 | 0.017 |
| 2 | Q08380 | Galectin-3-binding protein | 3.39 | <0.001 |
| 2 | P51884 | Lumican | 2.00 | <0.001 |
| 2 | P11226 | Mannose-binding protein C | 1.64 | 0.001 |
| 2 | P08253 | 72 kDa type IV collagenase | 1.45 | 0.038 |
| 2 | Q99784 | Noelin | 1.45 | <0.001 |
| 2 | P19652 | Alpha-1-acid glycoprotein 2 | 2.14 | <0.001 |
| 2 | Q9NPG4 | Protocadherin-12 | 1.72 | <0.001 |
| 2 | Q96PD5 | N-acetylmuramoyl-L-alanine amidase | 2.10 | <0.001 |
| 2 | Q6UXB8 | Peptidase inhibitor 16 | 1.54 | <0.001 |
| 2 | P01833 | Polymeric immunoglobulin receptor | 1.97 | <0.001 |
| 2 | P55058 | Phospholipid transfer protein | 1.36 | 0.004 |
| 2 | Q15166 | Serum paraoxonase/lactonase 3 | 1.66 | <0.001 |
| 2 | Q92954 | Proteoglycan 4 | 1.32 | 0.040 |
| 2 | P07225 | Vitamin K-dependent protein S | 1.65 | <0.001 |
| 2 | O00391 | Sulfhydryl oxidase 1 | 1.39 | 0.012 |
| 2 | P08185 | Corticosteroid-binding globulin | 1.42 | 0.004 |
| 2 | P05546 | Heparin cofactor 2 | 1.82 | 0.031 |
| 2 | P04278 | Sex hormone-binding globulin | 2.16 | <0.001 |
| 2 | Q14515 | SPARC-like protein 1 | 1.50 | 0.017 |
| 2 | Q13103 | Secreted phosphoprotein 24 | 1.55 | 0.001 |
| 2 | P02787 | Serotransferrin | 1.45 | 0.015 |
| 2 | P49746 | Thrombospondin-3 | 1.69 | <0.001 |
| 2 | P35443 | Thrombospondin-4 | 1.47 | <0.001 |
| 2 | P24821 | Tenascin | 1.63 | <0.001 |
| 2 | P22105 | Tenascin-X | 1.55 | <0.001 |
| 3 | P04217 | Alpha-1B-glycoprotein | 1.30 | 0.012 |
| 3 | P33151 | Cadherin-5 | 1.71 | 0.015 |
| 3 | P05452 | Tetranectin | 1.46 | 0.004 |
| 3 | P02452 | Collagen alpha-1(I) chain | 1.89 | <0.001 |
| 3 | P02461 | Collagen alpha-1(III) chain | 1.44 | 0.028 |
| 3 | Q96IY4 | Carboxypeptidase B2 | 1.61 | 0.018 |
| 3 | P00748 | Coagulation factor XII | 1.68 | <0.001 |
| 3 | P00734 | Prothrombin | 1.43 | 0.019 |
| 3 | P23142 | Fibulin-1 | 1.51 | <0.001 |
| 3 | P02671 | Fibrinogen alpha chain | 2.12 | <0.001 |
| 3 | P02675 | Fibrinogen beta chain | 1.98 | <0.001 |
| 3 | P02679 | Fibrinogen gamma chain | 1.65 | <0.001 |
| 3 | P19823 | Inter-alpha-trypsin inhibitor heavy chain H2 | 1.47 | 0.002 |
| 3 | Q92859 | Neogenin | 1.58 | 0.038 |
| 3 | P41222 | Prostaglandin-H2 D-isomerase | 1.26 | 0.048 |
| 3 | Q15582 | Transforming growth factor-beta-induced protein ig-h3 | 1.47 | 0.002 |

**Supplementary Table 2:** Identified gene ontology biological process (GO) terms and Reactome pathways.

| **Database** | **Term ID** | **Pathway / GO term** | **NES** | **P_FDR_** | **Measured proteins** |
| --- | --- | --- | --- | --- | --- |
| GO | GO:0006090 | pyruvate metabolic process | 1.831 | 0.0324 | 8 |
| GO | GO:0006091 | generation of precursor metabolites and energy | 1.831 | 0.0324 | 8 |
| GO | GO:0015980 | energy derivation by oxidation of organic compounds | 1.831 | 0.0324 | 8 |
| GO | GO:0046496 | nicotinamide nucleotide metabolic process | 1.831 | 0.0324 | 8 |
| GO | GO:0072524 | pyridine-containing compound metabolic process | 1.831 | 0.0324 | 8 |
| GO | GO:0009141 | nucleoside triphosphate metabolic process | 1.831 | 0.0324 | 8 |
| GO | GO:0009144 | purine nucleoside triphosphate metabolic process | 1.831 | 0.0324 | 8 |
| GO | GO:0009150 | purine ribonucleotide metabolic process | 1.831 | 0.0324 | 8 |
| GO | GO:0009205 | purine ribonucleoside triphosphate metabolic process | 1.831 | 0.0324 | 8 |
| GO | GO:0009259 | ribonucleotide metabolic process | 1.831 | 0.0324 | 8 |
| GO | GO:0019693 | ribose phosphate metabolic process | 1.831 | 0.0324 | 8 |
| GO | GO:0046034 | ATP metabolic process | 1.831 | 0.0324 | 8 |
| GO | GO:0006096 | glycolytic process | 1.740 | 0.0324 | 7 |
| GO | GO:0006195 | purine nucleotide catabolic process | 1.740 | 0.0324 | 7 |
| GO | GO:0009060 | aerobic respiration | 1.740 | 0.0324 | 7 |
| GO | GO:0009132 | nucleoside diphosphate metabolic process | 1.740 | 0.0324 | 7 |
| GO | GO:0009134 | nucleoside diphosphate catabolic process | 1.740 | 0.0324 | 7 |
| GO | GO:0009135 | purine nucleoside diphosphate metabolic process | 1.740 | 0.0324 | 7 |
| GO | GO:0009137 | purine nucleoside diphosphate catabolic process | 1.740 | 0.0324 | 7 |
| GO | GO:0009154 | purine ribonucleotide catabolic process | 1.740 | 0.0324 | 7 |
| GO | GO:0009166 | nucleotide catabolic process | 1.740 | 0.0324 | 7 |
| GO | GO:0009179 | purine ribonucleoside diphosphate metabolic process | 1.740 | 0.0324 | 7 |
| GO | GO:0009181 | purine ribonucleoside diphosphate catabolic process | 1.740 | 0.0324 | 7 |
| GO | GO:0009185 | ribonucleoside diphosphate metabolic process | 1.740 | 0.0324 | 7 |
| GO | GO:0009191 | ribonucleoside diphosphate catabolic process | 1.740 | 0.0324 | 7 |
| GO | GO:0009261 | ribonucleotide catabolic process | 1.740 | 0.0324 | 7 |
| GO | GO:0016052 | carbohydrate catabolic process | 1.740 | 0.0324 | 7 |
| GO | GO:0019364 | pyridine nucleotide catabolic process | 1.740 | 0.0324 | 7 |
| GO | GO:0034655 | nucleobase-containing compound catabolic process | 1.740 | 0.0324 | 7 |
| GO | GO:0045333 | cellular respiration | 1.740 | 0.0324 | 7 |
| GO | GO:0046031 | ADP metabolic process | 1.740 | 0.0324 | 7 |
| GO | GO:0046032 | ADP catabolic process | 1.740 | 0.0324 | 7 |
| GO | GO:0072523 | purine-containing compound catabolic process | 1.740 | 0.0324 | 7 |
| GO | GO:0072526 | pyridine-containing compound catabolic process | 1.740 | 0.0324 | 7 |
| GO | GO:1901292 | nucleoside phosphate catabolic process | 1.740 | 0.0324 | 7 |
| GO | GO:0048522 | positive regulation of cellular process | 1.699 | 0.0347 | 95 |
| GO | GO:0032787 | monocarboxylic acid metabolic process | 1.784 | 0.0446 | 10 |
| R | R-HSA-173623 | Classical antibody-mediated complement activation | -2.276 | 0.0288 | 22 |
| R | R-HSA-9662851 | Anti-inflammatory response favouring Leishmania parasite infection | -2.245 | 0.0288 | 19 |
| R | R-HSA-9664433 | Leishmania parasite growth and survival | -2.245 | 0.0288 | 19 |
| R | R-HSA-2029481 | FCGR activation | -2.223 | 0.0288 | 17 |
| R | R-HSA-2029485 | Role of phospholipids in phagocytosis | -2.223 | 0.0288 | 17 |
| R | R-HSA-9664323 | FCGR3A-mediated IL10 synthesis | -2.223 | 0.0288 | 17 |
| R | R-HSA-9938026 | Immunoglobulin maturation | -2.094 | 0.0288 | 22 |
| R | R-HSA-9938027 | Affinity selection of immunoglobulins | -2.094 | 0.0288 | 22 |
| R | R-HSA-2168880 | Scavenging of heme from plasma | -1.906 | 0.0288 | 26 |
| R | R-HSA-168898 | Toll-like Receptor Cascades | 1.827 | 0.0288 | 7 |
| R | R-HSA-5686938 | Regulation of TLR by endogenous ligand | 1.827 | 0.0288 | 7 |
| R | R-HSA-70171 | Glycolysis | 1.740 | 0.0288 | 7 |
| R | R-HSA-70326 | Glucose metabolism | 1.740 | 0.0288 | 7 |
| R | R-HSA-9679191 | Potential therapeutics for SARS | -2.041 | 0.0310 | 15 |
| R | R-HSA-2029480 | Fcgamma receptor (FCGR) dependent phagocytosis | -1.959 | 0.0310 | 19 |
| R | R-HSA-2029482 | Regulation of actin dynamics for phagocytic cup formation | -1.959 | 0.0310 | 19 |
| R | R-HSA-9664407 | Parasite infection | -1.959 | 0.0310 | 19 |
| R | R-HSA-9664417 | Leishmania phagocytosis | -1.959 | 0.0310 | 19 |
| R | R-HSA-9664422 | FCGR3A-mediated phagocytosis | -1.959 | 0.0310 | 19 |
| R | R-HSA-5690714 | CD22 mediated BCR regulation | -1.950 | 0.0310 | 14 |
| R | R-HSA-983695 | Antigen activates B Cell Receptor (BCR) leading to generation of second messengers | -1.950 | 0.0310 | 14 |
| R | R-HSA-983705 | Signaling by the B Cell Receptor (BCR) | -1.950 | 0.0310 | 14 |
| R | R-HSA-71387 | Metabolism of carbohydrates and carbohydrate derivatives | 1.771 | 0.0310 | 10 |
| R | R-HSA-166016 | Toll Like Receptor 4 (TLR4) Cascade | 1.761 | 0.0310 | 6 |
| R | R-HSA-166786 | Creation of C4 and C2 activators | -1.970 | 0.0341 | 27 |
| R | R-HSA-2454202 | Fc epsilon receptor (FCERI) signaling | -1.959 | 0.0351 | 13 |
| R | R-HSA-2730905 | Role of LAT2/NTAL/LAB on calcium mobilization | -1.959 | 0.0351 | 13 |
| R | R-HSA-2871796 | FCERI mediated MAPK activation | -1.959 | 0.0351 | 13 |
| R | R-HSA-2871809 | FCERI mediated Ca+2 mobilization | -1.959 | 0.0351 | 13 |
| R | R-HSA-2871837 | FCERI mediated NF-kB activation | -1.959 | 0.0351 | 13 |
| R | R-HSA-9658195 | Leishmania infection | -1.787 | 0.0483 | 21 |
| R | R-HSA-9824443 | Parasitic Infection Pathways | -1.787 | 0.0483 | 21 |
| R | R-HSA-166663 | Initial triggering of complement | -1.721 | 0.0483 | 34 |
| R | R-HSA-166058 | MyD88:MAL(TIRAP) cascade initiated on plasma membrane | 1.608 | 0.0483 | 5 |
| R | R-HSA-168179 | Toll Like Receptor TLR1:TLR2 Cascade | 1.608 | 0.0483 | 5 |
| R | R-HSA-168188 | Toll Like Receptor TLR6:TLR2 Cascade | 1.608 | 0.0483 | 5 |
| R | R-HSA-181438 | Toll Like Receptor 2 (TLR2) Cascade | 1.608 | 0.0483 | 5 |
| R | R-HSA-5602358 | Diseases associated with the TLR signaling cascade | 1.608 | 0.0483 | 5 |
| R | R-HSA-5602498 | MyD88 deficiency (TLR2/4) | 1.608 | 0.0483 | 5 |
| R | R-HSA-5603041 | IRAK4 deficiency (TLR2/4) | 1.608 | 0.0483 | 5 |
| R | R-HSA-70263 | Gluconeogenesis | 1.589 | 0.0496 | 5 |
